# The Effect of Combined Oral Contraception on Adolescent Mental Health: The Generation R Study

**DOI:** 10.64898/2026.12.22.26371230

**Authors:** C.A. Enthoven, A. Dijkzeul, L. Al-Hassany, L. Gerritsen, Y. Mou, R.B. Flint, A.G.M.G.J. Mulders, R.P. Peeters, P.W. Jansen, J.A. Labrecque

**Author notes:** Correspondence to: Clair A. Enthoven, Department of Child and Adolescent Psychiatry/Psychology, Erasmus MC Rotterdam.

## Abstract

**Aims:** Oral contraception is widely used and considered safe, yet emotional side effects are a common reason for discontinuation or switching methods. Research on oral contraception and mental health has yielded inconsistent results, partly due to missing data on contraceptive history and a lack of studies in first-time adolescent users. Target trial emulation reduces such biases by analyzing observational data as if emulating a clinical trial. This study aimed to estimate the effect of the combined oral contraceptive pill (COCP; ethinyl estradiol 30 µg / levonorgestrel 150 µg) in first time adolescent users on internalizing and depressive symptoms around age 18 years.

**Methods:** Pharmacy dispensing records on hormonal contraception were linked to data from the population-based birth cohort Generation R. Sequential target trials were emulated monthly from age 13 to age 17 years. Eligibility criteria were assessed at each trial and internalizing and depressive symptoms were measured with the Youth Self Report around 18 years. Observational analogues of intention-to-treat effects were estimated using covariate-adjusted linear models, and adherence-adjusted effects were estimated similarly after censoring non-adherent participants.

**Results:** Across 46 pooled trials, 505 first-time COCP users were matched with 2019 controls (non-users). Participants were on average 15.57 (SD 0.91) years old at inclusion in a trial with average follow-up time of 2.78 (SD 1.09) years. Across follow-up, non-adherence to COCP treatment was 47.3% among COCP users (27.9% switched methods and 19.4% discontinued), and 44.2% among controls (started using a hormonal method). The observational analogue of the intention-to-treat effect of COCP initiation on internalizing symptoms was β=-0.03 (95% CI=-0.13; 0.06); and the results suggested additive effect-modification by age at initiation (β=-0.10; 95% CI=-0.21; 0.01). After censoring non-adherent participants, the observational analogue of the adherence adjusted effect on internalizing symptoms was β=-0.23 (95% CI=-0.39;-0.06). We did not find evidence for additive effect-modification by baseline internalizing symptoms, attention-deficit/hyperactivity disorder symptoms, acne and genetic predisposition to major depressive disorder, anxiety and bipolar disorder. Results for depressive symptoms were similar.

**Conclusions:** When modelling observational data as a clinical trial, we found no evidence that COCP increases internalizing or depressive symptoms in first-time adolescent users. Among adherent participants, COCP initiation may even reduce these symptoms. However, almost half of the COCP users switched or discontinued use, likely reflecting side effects. Our results therefore support a trial-and-error approach to contraception, with information about alternatives available from the start and monitoring after initiation to support women in contraceptive decision making.

## Introduction

Oral contraceptive use has extensively increased in the past two decades and is now being used by 105 million women worldwide (United Nations 2019). Nevertheless, recent data point toward a trend of declining use in some European countries (Johnson-Hall 2023, *Sexual and Reproductive Health Services, England (Contraception) 2022/23* 2023, Rutgers/Soa Aids Nederland 2024, McNee et al. 2025). In the Netherlands for example, a steep decline in oral contraceptive use was observed from 74% in 2012 to 46% in 2023 among 13-to-24-year-old sexually active females. Half of the non-users reported not wanting to use hormones, while a third mentioned that they had experienced side effects (Rutgers/Soa Aids Nederland 2024). Among users, psychological side effects have been reported by 44% and are a main reason for not using or discontinuing oral contraception (Martell et al. 2023, Otte et al. 2023, Niemann et al. 2025).

Sex hormones influence cognitive and emotional processing and may play a role in mood disorders (Garcia et al., 2018). However, observational studies examining the relationship between hormonal contraception and mental health have produced inconsistent findings. While some studies found an increased risk of depression (Skovlund et al. 2016, Zettermark et al. 2021, Johansson et al. 2023), others found no such risk (de Wit et al. 2020, Lundin et al. 2022, Toffol et al. 2025) and some even suggested a protective effect (Keyes et al. 2013, Doornweerd et al. 2022). These discrepancies may reflect methodological limitations, including lack of baseline mental health data, inadequate control for confounding factors, and failure to account for changes in contraceptive use over time, which can introduce a healthy user bias (Chen et al., 2025; Larsen et al., 2025).

Randomized controlled trials (RCTs) can help to address these limitations. Indeed, a meta-analysis of twelve RCTs found no evidence that hormonal contraception affects depressive symptoms (de Wit et al. 2021b). However, most RCTs included only adult participants with unknown histories of hormonal contraceptive use. This is an important research gap, given that two large observational studies found that initiating oral contraception during adolescence, in particular, was associated with a higher incidence of depression (Skovlund et al. 2016, Johansson et al. 2023). This highlights the need for studies specifically focused on first-time use during adolescence.

The inconsistencies in the existing literature may also point to individual differences in how people respond to hormonal contraception. Pre-existing conditions such as depressive disorders, attention-deficit/hyperactivity disorder (ADHD), or internalizing symptoms have been suggested to modify its effect (Young et al. 2007, Lundin et al. 2017, 2023, Bosmans et al. 2025). However, because mood disorders typically onset in early adulthood (Solmi et al. 2022), studying additive effect modification by mental health disorders in adolescence is challenging. Polygenic scores can capture genetic predisposition to mental health, enabling the study of additive effect modification even before a diagnosis is made.

In this study, we combined data from the population-based birth cohort Generation R with contraception dispense data from pharmacies to estimate the effect of the most prescribed COCP in the Netherlands, ethinyl estradiol 30 µg combined with levonorgestrel 150 µg, in adolescence on internalizing and depressive symptoms around age 18 years. We also estimated potential additive effect modification by age at initiation, baseline internalizing symptoms, attention-deficit/hyperactivity disorder symptoms, acne and genetic predisposition to mental health disorders.

## Methods

### Study population

This study is embedded within Generation R, a population-based birth cohort in Rotterdam, The Netherlands. The cohort has previously been described in detail (Jaddoe et al. 2006, Kooijman et al. 2016). Briefly, all pregnant women who resided in Rotterdam with a due date between April 2002 and January 2006 were invited to participate. In total, 9778 (response rate 61%) women were enrolled in Generation R. Data collection spans from foetal life until young adulthood, with data being collected at the research centre around the ages of 6, 10, 14 and 18 years. For this study, data from the waves around ages 14 and 18 years was used (calendar years 2016-2024). The study has been approved by the Medical Ethics Committee of Erasmus MC in Rotterdam, The Netherlands, and is conducted in accordance with the Declaration of Helsinki of the World Medical Association. Written informed consent was obtained from all participants (from age 12 years) and parents (until child reached age of 16 years).

### Pharmacy records

Pharmacy records were retrieved for each participant from the Generation R cohort who gave consent to link their data with external resources. Drug dispensing records for any contraceptive method were collected from the age of 10 years until December 2024, whereas records for psychotropic drugs were collected from the age of 8 years until December 2024. We received the generic product characteristics (GPK code and description), the ATC code and components, quantity, purchasing unit, dosage and dispense date. The preferred COCP as recommended by the Dutch clinical guideline consists of ethinyl estradiol 30 µg and levonorgestrel 150 µg (ATC code G03AA07) (Damen & Kurver 2020). Therefore, we studied assignment to ethinyl estradiol 30 µg combined with levonorgestrel 150 µg as exposure variable, hereafter referred to as COCP. Participants who used another type of hormonal contraception were excluded from the analyses, since these groups were too small to study separately. Data on pharmacy dispensing records were obtained from The Dutch Foundation for Pharmaceutical Statistics (SFK) (https://www.sfk.nl/, 31-11-2026). The SFK collects exhaustive data from more than 98% of community pharmacies, hospital outpatient pharmacies and dispensing general practitioners in The Netherlands since 1990.

### Study design

The study protocol was pre-registered at Open Science Framework (https://doi.org/10.17605/OSF.IO/SZJ4H). Deviations from the protocol are explained in the Supplementary Methods. Although this is an observational study, the analysis was designed to emulate a randomized controlled trial as closely as possible, with confounder adjustment to emulate randomization. We followed the Transparent Reporting of Observational Studies Emulating a Target Trial (TARGET) guideline (Cashin et al. 2025). We identified all 13-year-old adolescents who met the eligibility criteria on the day they turned 13 and followed them until outcome measurement around age 18 years. Individuals could meet the eligibility criteria at multiple times during the follow-up period. We classified participants into the treatment arm if they filled a prescription of COCP in the month after the start of the trial and into the control arm if they did not fill a prescription of any hormonal contraceptive method. Therefore, we emulated multiple target trials with a new trial starting each month from age 13 to age 17 and allowed individuals to participate in multiple trials depending on eligibility. This age range was chosen because the youngest eligible participant initiated COCP at 13.0 years, and the oldest participant at the research wave around 14 years was 16.81 years old.

General eligibility criteria were that individuals were assigned female at birth (n=4807), had a linkage with pharmacy records (n=1840), had provided information on age at menarche (n=1719), and had no hypertension and diabetes (none; n=1719). The following eligibility criteria were assessed at the start of each trial: Participants are between age 13 and 17, have had their menarche, their covariates were measured prior to the start of the trial and their outcome assessment visit >6 months ahead. Exclusion criteria were: Participants have used any hormonal contraceptive method or hormonal therapy (ATC-codes G03 or G02B), or antiepileptics due to decreased effectivity of COCP (ATC-codes N03) (Table 1). At the start of each sequential trial, eligibility criteria were reassessed. This means individuals can be eligible for some but not all trials. For example, someone who initiates hormonal contraception or hormonal treatment would be ineligible for all future trials. Similarly, someone who had not had their menarche would not be eligible for any trial until their menarche. In total, 1597 individuals were eligible for at least one emulated trial. We matched maximum 4 participants in the control arm for each participant who was assigned to the COCP arm based on a maximum difference of 6 months in age at menarche. This resulted in 289 individuals not being matched, leaving 1308 unique individuals represented in the trials. Since individuals could participate in multiple trials, a total of 2524 participants were included in the person-trials across all emulated target trials (Figure 2), of whom 505 participants who initiated COCP were matched with 2019 controls in a total of 46 sequential trials (Supplementary Table S1). Table 1 shows a detailed description of the target trial protocol and observational emulation.

**Figure 1:**
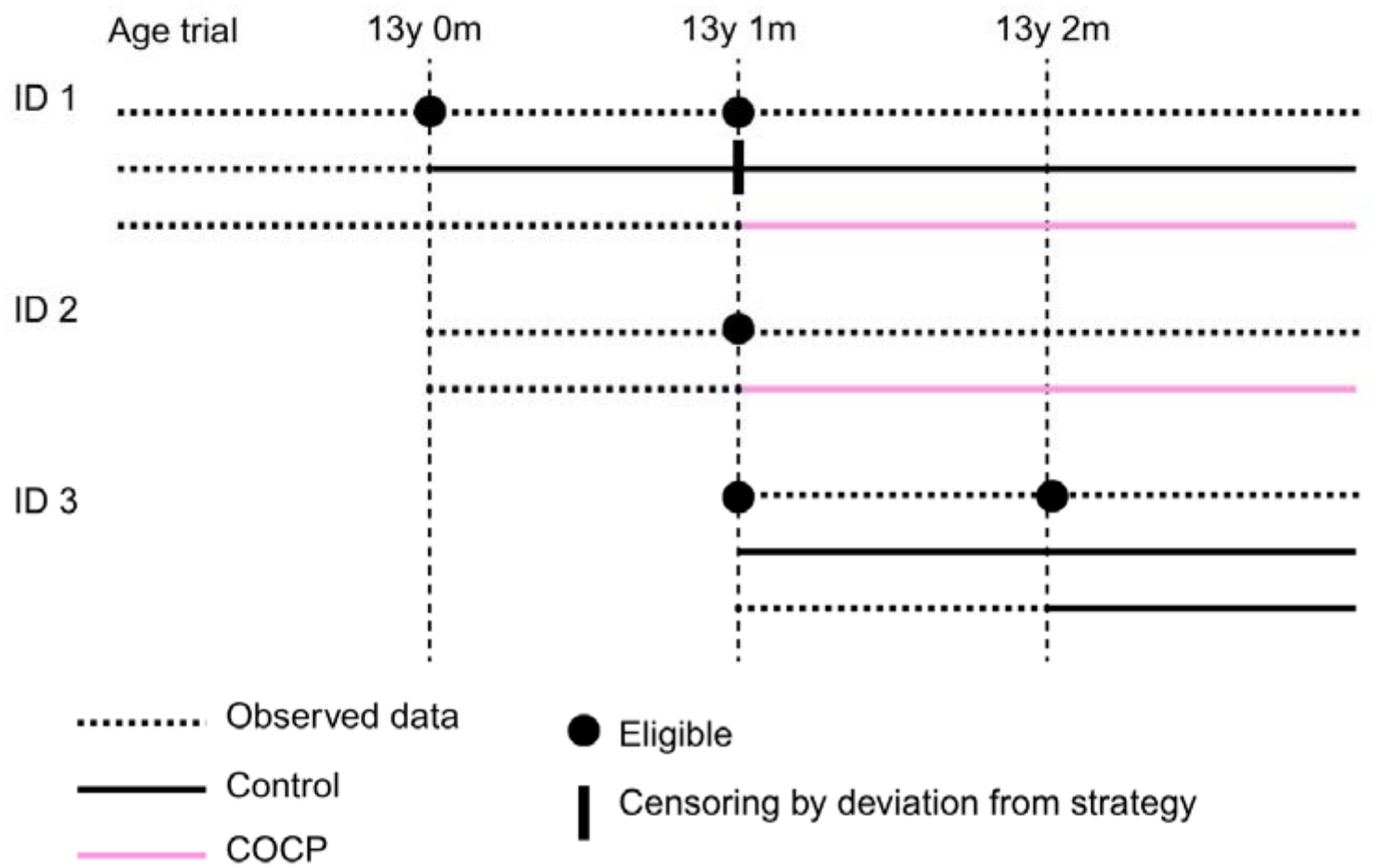
Illustration of sequential emulated trials. ID 1 had observed data prior to start of the first trial. At the start of the first trial (13y 0m), the participant was eligible and classified as control. At the start of the second trial (13y 1m), the participant was still eligible and classified as COCP treatment. Thus, the participant deviated from strategy in the first trial and was therefore censored for the adherence adjusted analysis in the first, but not in the second trial. ID 2 had observed data from the first trial onwards. At the start of the second trial (13y 1m), the participant became eligible and was classified as COCP treatment. ID 3 had observed data and was eligible at the start of the second trial (13y 1m) and was classified as control. At the start of the third trial (13y 2m), the participant was still eligible and again classified as control.

**Figure 2:**
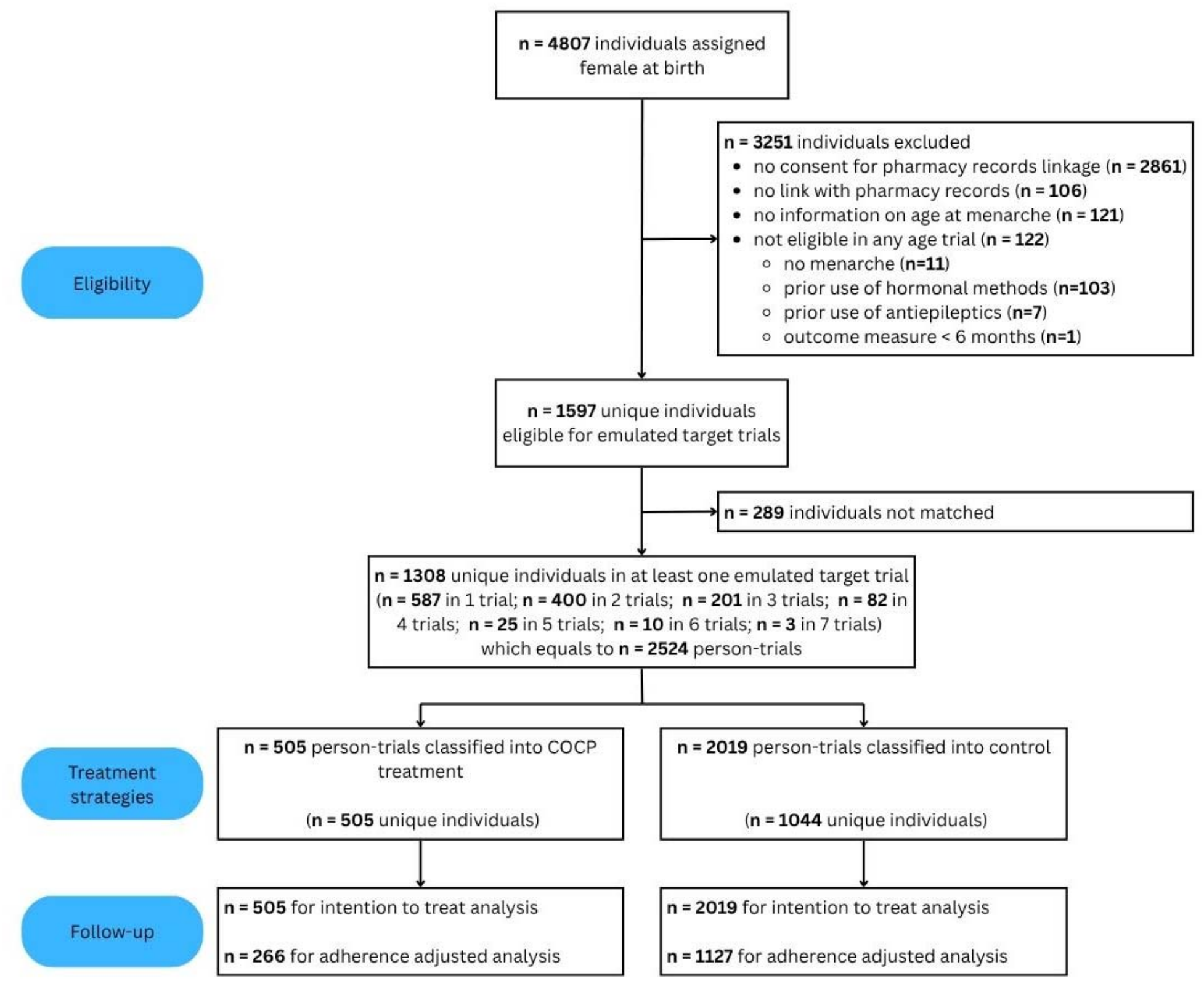
Flow diagram for sequential trial emulation. Participant flow diagram for the observational emulation. *COCP= Combined Oral Contraceptive Pill with ethinyl estradiol 30 µg and levonorgestrel 150 µg*

**Table 1:** Target trial protocol and observational emulation.

|  |  | **Target trial** | **Observational emulation** |
|---|---|---|---|
| **Causal estimand** | **Eligibility criteria** | *Women between 13 and 17 years;<br>Post-menarche;<br>No diabetes and hypertension;<br>No history of hormonal treatment (ATC G03 or G02B);<br>No history of antiepileptics (ATC N03).* | *Same, in addition:<br>A link with pharmacy records data;<br>No missing data on age at menarche;<br>Baseline covariates were measured prior to inclusion;<br>Outcome measurement >6 months ahead.* |
|  | **Treatment strategies** | *Filled a prescription of COCP with ethinyl estradiol 30µm and levonorgestrel 150µm or placebo.* | *Filled a prescription of COCP with ethinyl estradiol 30µm and levonorgestrel 150µm or did not fill a prescription of any hormonal (contraceptive) method.* |
|  | **Assignment procedures** | *Eligible individuals would be randomly assigned to treatment strategies and would not be aware of their treatment allocation.* | *Eligible individuals were prescribed the treatment strategies. For each participant who was assigned to the treatment arm, a maximum of 4 participants in the control arm were matched based on age at menarche (maximum 6 months difference). Participants were aware of their treatment and those who initiated another hormonal method were excluded.* |
|  | **Follow-up** | *Follow-up would start at time of assignment to the treatment strategies and end at the age of 18 years.* | *Follow-up started in the month that individuals were assigned to the treatment strategies and ended when they participated in the research wave around 18 years.* |
|  | **Outcome(s)** | *Internalizing and depressive symptoms would be measured with the validated Youth Self Report.* | *Internalizing and depressive symptoms were measured with the validated Youth Self Report.* |
|  | **Causal contrast(s)** | *We would estimate the intention-to-treat effect and the adherence adjusted effect.* | *We estimated the observational analogue of the intention-to-treat and adherence adjusted effects.* |
|  | **Identifying assumptions** | *For the intention-to-treat effect, we would assume random treatment assignment and random loss-to-follow up.<br>For the adherence adjusted effect, we would additionally assume conditional exchangeability of adherence and outcome, nondifferential censoring, and positivity (a nonzero probability of receiving each treatment for every combination of confounders).* | *For the observational analogue of the intention-to-treat effect, we assumed conditional exchangeability after adjustment for confounders at baseline, missing data completely at random, baseline variables to be stable over time for participants who participated in sequential age trials after their baseline measurement, and positivity.<br>For the observational analogue of the adherence adjusted effect, we additionally assumed conditional exchangeability of adherence and outcome, and nondifferential censoring.* |
|  | **Data analysis** | *Prior to analysis, missing data on the covariates or outcomes would be imputed using multivariate imputation by chained equations.<br>For the intention-to-treat effect, linear regression models would be used with treatment assigned at baseline on internalizing symptoms, and depressive symptoms.<br>For the adherence adjusted effect, similar models would be used excluding participants who would be censored due to non-adherence. Inverse probability of censoring weighting would be applied to the uncensored.* | *Prior to analysis, missing data on the covariates or outcomes were imputed using multivariate imputation by chained equations.<br>For the observational analogue of the intention-to-treat effect, linear regression models were used with COCP (y/n) assigned at baseline on internalizing symptoms, and depressive symptoms, adjusted for confounders. Bootstrapping was used to obtain the 95% confidence intervals.<br>For the observational analogue of the adherence adjusted effect, similar models were used excluding participants who were censored due to non-adherence. Inverse probability of censoring weighting was applied to the uncensored.* |

### Outcomes

Internalizing symptoms were measured with the validated Youth Self Report around the age of 18 years. The Youth Self Report assesses emotional and behavioural problems, including 112 items measured on a 3-point Likert scale (0 = not true, 1 = somewhat or sometimes true, and 2 = very true or often true) (Achenbach 2001). We calculated mean scale scores for internalizing (emotional) problems based on 31 items. In order to compare our results with existing literature focusing mostly on depression, the secondary outcome is the DSM oriented depression mean score, which is based on 13 items. As sensitivity analyses, we used parent reported internalizing symptoms based on 32 items from the Child Behavior CheckList (Achenbach 2001). Mean scores were calculated by averaging the items related to those scores while allowing for 25% missing items and standardized to a mean of 0 and an SD of 1 to improve interpretability. Cronbach’s alphas were 0.89 for internalizing symptoms, 0.75 for depressive symptoms and 0.91 for parent-reported internalizing symptoms within our study population (n=2524).

### Effect-modifiers

The following variables were selected to evaluate additive effect-modification. First, we evaluated age at COCP initiation, because prior research showed that COCP initiation in adolescence may be related to a higher risk of depression as compared to COCP initiation in adulthood (Skovlund et al. 2016, Johansson et al. 2023). Second, some adolescents may initiate COCP because they experienced acne (Grandi et al. 2023), it is therefore likely that COCP will improve mental health for them more than for those without acne. Third, we tested baseline internalizing, depressive and ADHD symptoms, because these pre-existing conditions have been suggested to modify the effect of COCP on depression (Young et al. 2007, Lundin et al. 2017, 2023, Bosmans et al. 2025). Fourth, we studied additive effect-modification by genetic predisposition to mood disorders, i.e. polygenic scores for MDD, anxiety and bipolar disorder, because mood disorders typically onset after adolescence in early adulthood (Solmi et al. 2022). Details on the measurement of the effect-modifiers can be found in Supplementary Table S2.

### Covariates

COCP users may differ from controls in pre-existing mental health symptoms, ADHD symptoms, parental country of birth, socioeconomic characteristics, religiosity, Body Mass Index (BMI), age at menarche and indications for COCP initiation, such as sexual debut and acne (de Wit et al. 2020, Hirth et al. 2020, Doornweerd et al. 2022). We therefore adjusted for the following covariates: internalizing or depressive symptoms (depending on the outcome) measured around the age of 14 years, parental country of birth, or first ten genetic principal components (for analyses with PGS), maternal education, maternal religion, BMI, acne, age at menarche and age at sexual debut. Details on the measurement of the covariates can be found in Supplementary Table S2.

### Non-adherence

Non-adherence to COCP treatment was defined as either: 1) a participant who was initially assigned to control, but initiated a hormonal contraceptive method or hormonal treatment after the start of the trial; 2) a participant who was initially assigned to COCP, but switched to a different dose or type or to another hormonal contraceptive method after the start of the trial; or 3) a participant who was initially assigned to COCP, but had from start to end of follow-up a medication possession rate lower than 0.8 (Steinkellner et al. 2010, Pittman et al. 2011). The medication possession rate was calculated by dividing the time from initiation to outcome by the number of dispensed pills * daily dosage using the CMA5() function from the AdhereR R package (Dima & Dediu 2017). One strip of the COCP with ethinyl estradiol 30 µg and levonorgestrel 150 µg consists of 21 active pills, typically taken over 28 days with a seven-day pill-free interval. Some users take multiple strips consecutively, skipping the pill-free interval. Since information on individual pill-taking patterns was unavailable, we assigned a uniform daily dosage of 0.75 to all participants based on the standard 21/7 regimen. As a result, participants who skipped the pill-free interval had a higher medication possession rate and were therefore more likely to adhere.

## Statistical analyses

Prior to analyses, missing data on the covariates and the outcomes were imputed using multivariate imputation by chained equations (Buuren & Groothuis-Oudshoorn 2011). The number of missing data on the covariates is shown in Table 2, and the number of missing data on the outcomes was n=594 (23.5%) for internalizing symptoms, n=597 (23.7%) for depressive symptoms, and n=711 (28.2%) for parent reported internalizing symptoms. Firstly, the observational analogue of the intention-to-treat effect was estimated using linear regression models with COCP initiation (y/n) as exposure and internalizing and depressive symptoms around the age of 18 years as outcome, adjusted for the covariates mentioned previously. Secondly, the adherence-adjusted effect is considered the effect that would have been observed if everyone remained on their initial treatment throughout the follow-up (Hernán et al. 2008). The observational analogue of the adherence adjusted effect was estimated using similar models, except we censored participants if they did not adhere to their initial COCP assignment (n=1131). Inverse probability of censoring weighting was applied to the uncensored participants. Censoring probabilities for each participant were estimated by fitting a pooled logistic model of baseline covariates and COCP initiation on the probability of treatment adherence. Thirdly, additive effect modification was evaluated by reconstructing all models while adding interaction terms with age at start of the trial, acne, baseline symptoms, ADHD symptoms and PGS for MDD, anxiety and bipolar disorder in separate models. For the analyses with PGS, participants without genetic data were excluded. Sequential trials were emulated for the two independently genotyped subsamples separately (n=1656 and n=572), which were then meta-analysed, leaving a sample of n=2228 for the intention-to-treat, and n=1209 for the adherence-adjusted analyses.

**Table 2.** Characteristics of COCP users and controls after pooling sequential emulated trials.

|  | Controls (N=2019) | COCP users (N=505) | Total (N=2524) | P-value |
|---|---|---|---|---|
| **Age at inclusion, years** |  |  |  | 0.98 |
| Mean (SD) | 15.57 (0.91) | 15.56 (0.91) | 15.57 (0.91) |  |
| Range | 13.00 - 16.92 | 13.00 - 16.92 | 13.00 - 16.92 |  |
| **Follow-up time, years** |  |  |  | 0.32 |
| Mean (SD) | 2.79 (1.09) | 2.74 (1.06) | 2.78 (1.09) |  |
| Range | 0.59 - 7.83 | 0.60 - 6.81 | 0.59 - 7.83 |  |
| **Age at outcome, years** |  |  |  | 0.07 |
| Mean (SD) | 18.36 (0.60) | 18.30 (0.59) | 18.35 (0.60) |  |
| Range | 16.84 - 21.68 | 16.67 - 20.88 | 16.67 - 21.68 |  |
| **Maternal education, %** |  |  |  | 0.17 |
| Low | 275 (14.8%) | 84 (17.4%) | 359 (15.3%) |  |
| Mid-low | 603 (32.5%) | 139 (28.8%) | 742 (31.7%) |  |
| Mid-high | 421 (22.7%) | 123 (25.5%) | 544 (23.2%) |  |
| High | 559 (30.1%) | 137 (28.4%) | 696 (29.7%) |  |
| N missing | 161 | 22 | 183 |  |
| **Parental country of birth, %** |  |  |  | < 0.01 |
| Non-Dutch | 783 (39.6%) | 131 (26.1%) | 914 (36.9%) |  |
| Dutch | 1193 (60.4%) | 371 (73.9%) | 1564 (63.1%) |  |
| N missing | 43 | 3 | 46 |  |
| **Maternal religion, %** |  |  |  | < 0.01 |
| Yes | 669 (39.6%) | 101 (22.9%) | 770 (36.2%) |  |
| No | 1020 (60.4%) | 340 (77.1%) | 1360 (63.8%) |  |
| N missing | 330 | 64 | 394 |  |
| **Age at menarche, years** |  |  |  | 0.90 |
| Mean (SD) | 12.84 (1.25) | 12.83 (1.28) | 12.84 (1.25) |  |
| Range | 9.00 - 16.75 | 8.58 - 16.58 | 8.58 - 16.75 |  |
| **Age at sexual debut, years** |  |  |  | < 0.01 |
| Mean (SD) | 16.97 (1.60) | 16.01 (1.70) | 16.75 (1.67) |  |
| Range | 12.00 - 21.00 | 13.00 - 21.00 | 12.00 - 21.00 |  |
| No sexual debut, % | 226 (29.2%) | 29 (14.4%) | 255 (26.1%) |  |
| N missing | 1244 | 304 | 1548 |  |
| **Acne at baseline, %** |  |  |  | 0.04 |
| Yes | 896 (52.9%) | 253 (58.4%) | 1149 (54.0%) |  |
| No | 798 (47.1%) | 180 (41.6%) | 978 (46.0%) |  |
| N missing | 325 | 72 | 397 |  |
| **Body Mass Index at baseline, kg/m<sup>2</sup>** |  |  |  | < 0.01 |
| Mean (SD) | 20.24 (3.42) | 19.77 (2.77) | 20.14 (3.30) |  |
| Range | 13.92 - 35.42 | 14.29 - 32.05 | 13.92 - 35.42 |  |
| N missing | 135 | 33 | 168 |  |
| **Baseline internalizing symptoms, score** |  |  |  | 0.07 |
| Mean (SD) | 10.13 (7.63) | 10.89 (8.16) | 10.28 (7.74) |  |
| Range | 0.00 - 47.00 | 0.00 - 42.00 | 0.00 - 47.00 |  |
| N missing | 336 | 69 | 405 |  |
| **Baseline depressive symptoms, score** |  |  |  | 0.07 |
| Mean (SD) | 3.53 (3.27) | 3.86 (3.63) | 3.60 (3.35) |  |
| Range | 0.00 - 19.00 | 0.00 - 17.00 | 0.00 - 19.00 |  |
| N missing | 339 | 71 | 410 |  |
| **Baseline ADHD symptoms, score** |  |  |  | < 0.01 |
| Mean (SD) | 2.26 (2.44) | 2.93 (2.83) | 2.39 (2.54) |  |
| Range | 0.00 - 11.67 | 0.00 - 14.00 | 0.00 - 14.00 |  |
| N missing | 334 | 75 | 409 |  |
| **Baseline internalizing symptoms – parent reported, score** |  |  |  | 0.55 |
| Mean (SD) | 5.95 (5.92) | 6.21 (6.29) | 6.00 (6.00) |  |
| Range | 0.00 - 33.00 | 0.00 - 34.00 | 0.00 - 34.00 |  |
| N missing | 328 | 72 | 400 |  |

*COCP= Combined Oral Contraceptive Pill with ethinyl estradiol 30 µg and levonorgestrel 150 µg; SD= standard deviation; ADHD= attention-deficit/hyperactivity disorder***.**

We ran two sensitivity analyses. Firstly, we reran the regression analyses with parent reported measures of internalizing symptoms. Secondly, we emulated new sequential trials excluding participants who used psychotropic drugs at the start of the trial (ATC-codes N05, N06A, N06B and/or N06C) in order to avoid potential drug-drug interactions, leading to a sample of n=2254 for the intention-to-treat, and n=1236 for the adherence-adjusted analyses.

In all models, bootstrapping was used to obtain the 95% confidence intervals in order to account for the repeated use of individuals (Schomaker & Heumann 2018, Limozin et al. 2025). Standardized residual plots were assessed to check model assumptions. All analyses were conducted with R statistical software version 4.5.2 (R Foundation for Statistical Computing, Vienna, Austria).

## Results

Participants were on average 15.57 (SD 0.91) years old at inclusion and followed up for an average of 2.78 (SD 1.09) years (Table 2). First-time COCP users and controls had a similar follow-up time but differed in some of the baseline variables (Table 2). Of all COCP users (n=505), 27.9% (n=141) switched to another hormonal contraceptive method or used other hormonal medication after on average 1.43 (SD 1.06) years, and 19.4% (n=98) did not adhere based on a medication possession rate of less than 0.8. The ATC codes of methods the users switched to after baseline are shown in Supplementary Table S3. Out of all controls (n=2019), 44.2% (n=892) later started with a hormonal method after on average 1.42 (SD 1.00) years.

The observational analogue of the ITT effect for first-time users versus controls was β=-0.03 (95% CI=-0.13; 0.06) for internalizing symptoms. Additive effect-modification by acne, baseline symptoms, ADHD symptoms and genetic predisposition to MDD, anxiety and bipolar disorder was inconclusive given the wide 95% confidence intervals (Table 3). For age at initiation, the results are suggestive of additive effect-modification indicating less internalizing symptoms among first-time users who started at a later age (β=-0.10; 95% CI=-0.21; 0.01; Figure 3). Analyses with depressive symptoms as outcome showed similar results (Table 3; Figure 3).

**Figure 3:**
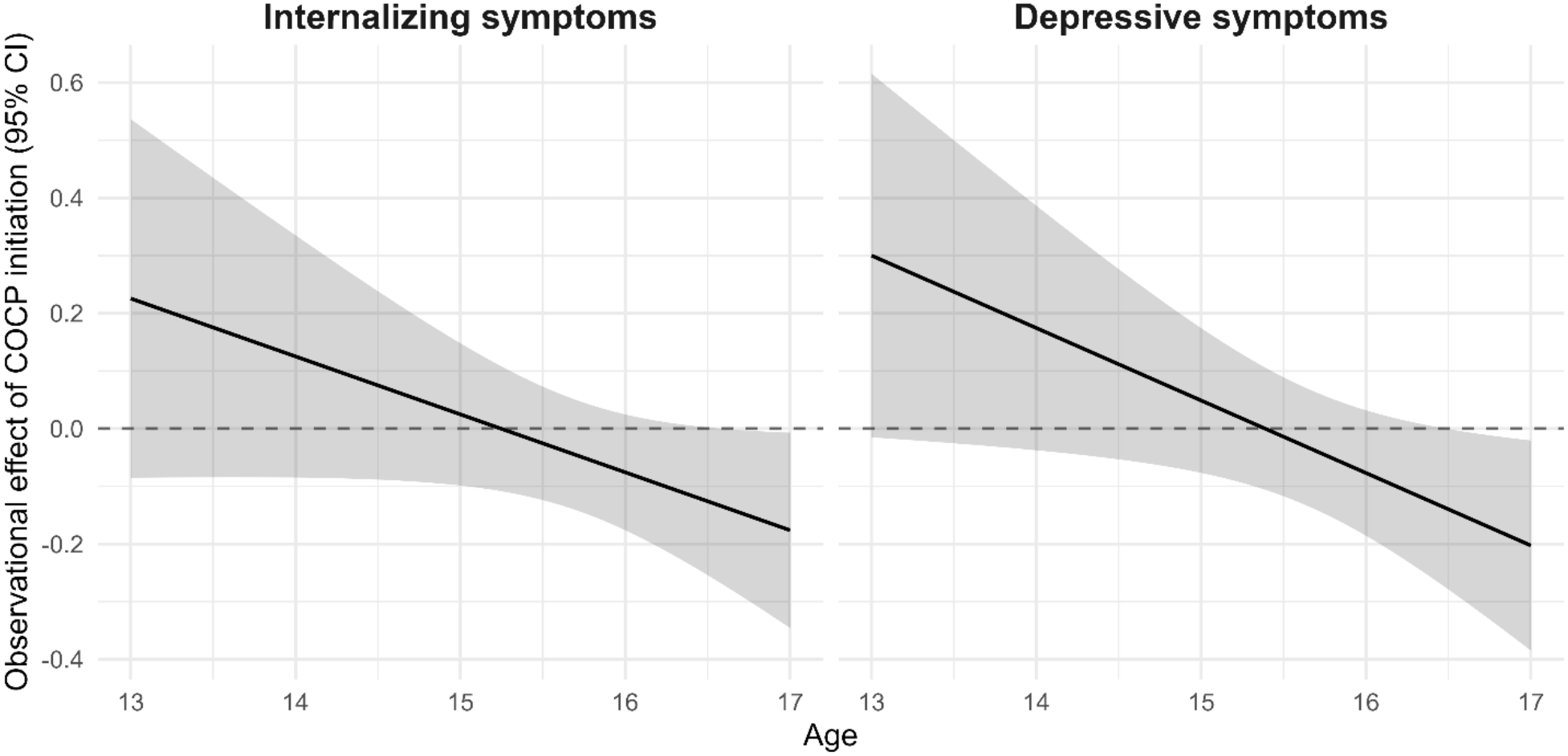
The observational analogue of the intention-to-treat effect on internalizing (left) and depressive (right) symptoms. The black line indicates the effect for each age; the grey area indicates the 95% confidence interval.

**Table 3:**
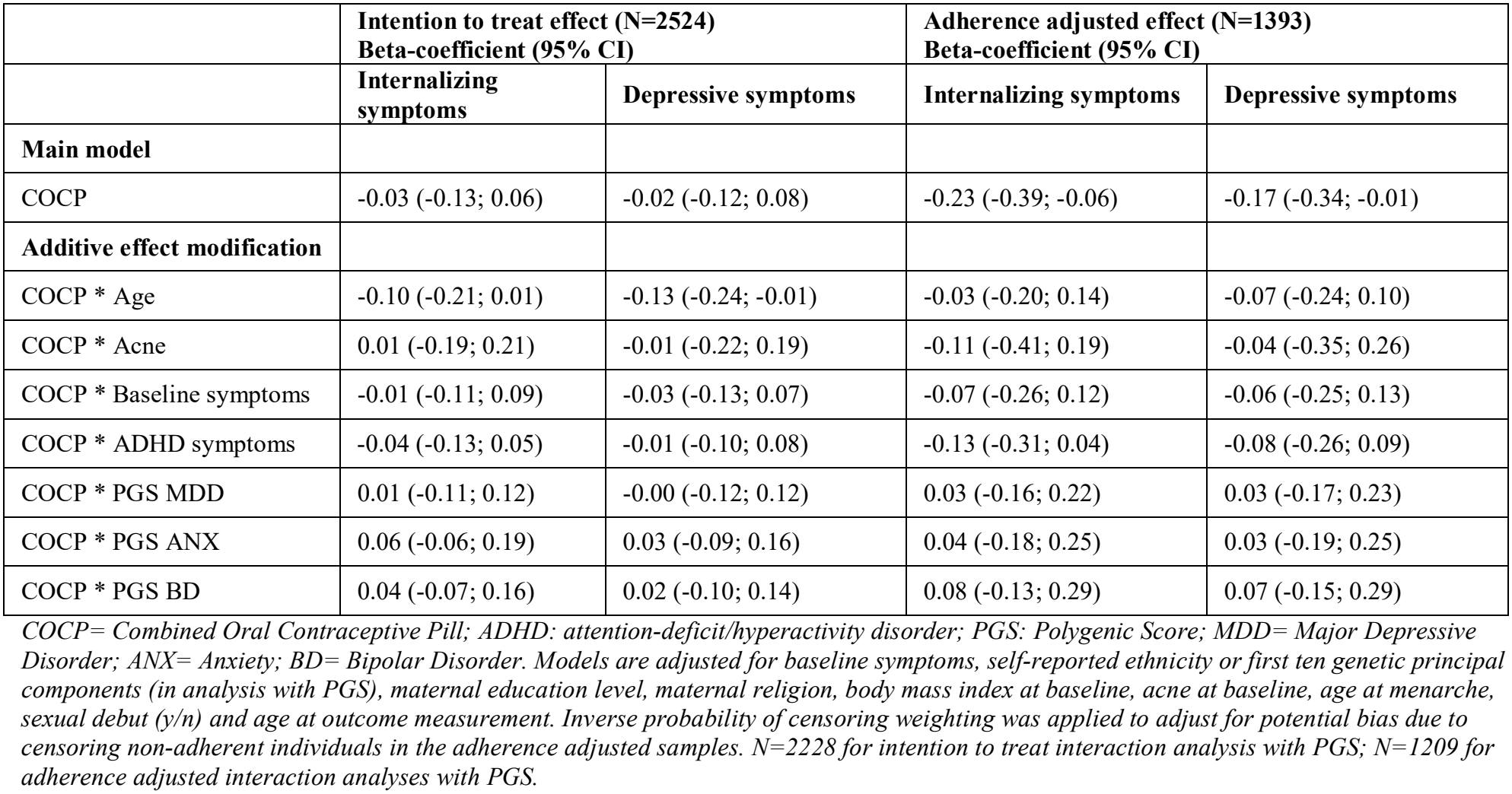
Estimated effects of COCP initiation between 13 and 17 years on internalizing and depressive symptoms and the interaction with age, acne, baseline symptoms, ADHD symptoms, and polygenic scores for MDD, anxiety and bipolar disorder.

After censoring non-adherent participants (n=1131, leaving n=1393), the observational analogue of the adherence adjusted effect showed that first-time users had on average 0.23 SD (95% CI= 0.39; 0.06) less internalizing symptoms as compared to controls. Additive effect-modification by age, acne, baseline symptoms, ADHD symptoms and genetic predisposition to MDD, anxiety and bipolar disorder was inconclusive given the wide 95% confidence intervals (Table 3). Analyses with depressive symptoms as outcome showed similar results (Table 3).

Sensitivity analyses with parent reported internalizing symptoms yielded similar results (Supplementary Table S4). Emulating trials excluding participants who used psychotropic medication prior to the start of the trial showed a similar observational analogue of the intention-to-treat effect (β=-0.02; 95% CI=-0.11; 0.07 for internalizing and β=0.01; 95% CI=-0.09; 0.10 for depressive symptoms). The observation analogue of the adherence adjusted effect was smaller as compared to the main analyses (β=-0.13;-0.29; 0.04 for internalizing and β=-0.04; 95% CI=-0.22; 0.13 for depressive symptoms).

## Discussion

In this observational study, we applied target trial emulation to estimate the effect of first-time use of COCP with ethinyl estradiol 30 µg and levonorgestrel 150 µg between age 13 to 17 years on later internalizing and depressive symptoms. We did not find any evidence that COCP use in adolescence may increase internalizing or depressive symptoms. Among adherent participants, findings even suggested a protective effect. We did not find evidence for additive effect modification by acne, pre-existing internalizing, depressive or ADHD symptoms, or a genetic predisposition to mental health disorders. However, the additive effect-modification by age at initiation suggested a more protective effect of COCP on internalizing or depressive symptoms among participants who initiated COCP at a later age.

Our findings are consistent with a meta-analysis of twelve RCTs, which found no evidence that hormonal contraception affects depressive symptoms (de Wit et al. 2021b). However, most of these RCTs recruited former hormonal contraception users, and critics have argued that individuals who tolerated hormonal contraception well may be more likely to participate in such trials than those who experienced mood-related side effects, potentially resulting in a healthy user bias (Larsen et al. 2025). By including only contraceptive-naive individuals, our study avoided this source of bias and still found no evidence that COCP with ethinyl estradiol 30 µg and levonorgestrel 150 µg increases internalizing or depressive symptoms. However, excluding non-adherent participants in our adherence-adjusted analysis may have resulted in an overrepresentation of individuals who tolerated COCP well. Although we applied censoring weights to the adherent participants to reduce this source of bias, we did not have information on reasons for non-adherence, such as the experience of side-effects, which may bias the censoring weight. Therefore, the reduced internalizing and depressive symptoms observed among COCP users in the adherence-adjusted analyses could have been influenced by a healthy user bias.

In contrast to this study, some large observational studies have provided evidence that hormonal contraception increases the risk of depression, especially when initiated in adolescence (Skovlund et al. 2016, Zettermark et al. 2021, Johansson et al. 2023). These studies drew on large registry databases from Denmark and Sweden, as well as data from the UK Biobank. While such large databases are highly valuable given their large sample sizes and extensive medical information, they often lack data on relevant confounding factors. For example, women may start using COCP when they become sexually active in order to prevent pregnancy, while early sexual debut has also been associated with more substance use and externalizing behaviour (Udell et al. 2010, Gambadauro et al. 2018). Similarly, some women start using COCP to reduce menstrual pain, premenstrual symptoms or acne, factors that may themselves be associated with increased depressive symptoms (Samuels et al. 2020, Lee et al. 2025, Cameron et al. 2025). The results of large registry studies could therefore have been influenced by confounding by indication. More fundamentally, the absence of menarche data in these studies is problematic. Physicians do not prescribe hormonal contraception to pre-menarche women. This means that the COCP user group would only include post-menarche participants, while the control group would include both pre- and post-menarche individuals. Since early menarche is associated with an increased risk of depression (Hirtz et al. 2022, Askelund et al. 2024, Jiang et al. 2025), failing to restrict to post-menarche participants – as many studies did (Skovlund et al. 2016, Zettermark et al. 2021, Johansson et al. 2023) – would inflate the apparent risk of depression among COCP users. By using strict eligibility criteria in our study design, we ensured only comparing post-menarche participants with each other.

Other evidence that hormonal contraception may cause mood-related side effects is based on surveys and qualitative studies. For example, research in the United States showed that 44% of the participants from a cross-sectional survey reported mood changes related to their hormonal contraception (Martell et al. 2023), and 33% of the participants who discontinued oral contraception within one year of initiation reported emotional side effects as reason to discontinue (Sanders et al. 2001). Qualitative studies also showed that mood-related side effects are important themes among those who quit hormonal contraceptives or switched methods (Wigginton et al. 2016, Otte et al. 2023, Beumer et al. 2025, Enthoven et al. 2025, Niemann et al. 2025, Jones et al. 2026). In our study, almost half of the COCP users switched to another dose or method, or they were not adhere likely due to discontinuation. Together, these findings suggest that half of the COCP users were not satisfied with this method. One possibility is mood-related side effects in perhaps a subgroup of women, which should be further investigated in future studies.

In line with previous literature, our study provided some evidence that age at initiation modified the observational analogue of the intention-to-treat effect (Skovlund et al. 2016, Anderl et al. 2020, Johansson et al. 2023), indicating that adolescents who initiated COCP at a later age had less internalizing or depressive symptoms as compared to adolescents who initiated COCP at the younger age. Our findings did not support evidence for additive effect-modification by baseline symptoms, ADHD symptoms, acne at baseline, or genetic predisposition to MDD, anxiety and bipolar disorder. This was somewhat surprising, given that some studies have suggested that pre-existing conditions such as internalizing symptoms, depressive disorders, or ADHD may modify the effect of COCP on mental health (Young et al. 2007, Lundin et al. 2017, 2023, Bosmans et al. 2025). One explanation could be that we used data from a population-based cohort, rather than purposely including participants with clinical diagnoses, and therefore potentially included too few participants with severe symptoms. Another possible explanation is that we had insufficient information to identify a subgroup who may respond differently to hormonal changes. This aligns with the hormonal sensitivity hypothesis, which proposes that a distinct subgroup of women is more susceptible to physical, psychological, and sexual symptoms related to hormonal fluctuations (Pope et al. 2017). For example, we lacked information on baseline premenstrual symptoms, even though the mental health of this group may in particular benefit from COCP use (de Wit et al. 2021a).

Strengths of this study include the availability of day-to-day data on COCP dispenses combined with prospective, population-based birth cohort data. This allowed us to apply strict eligibility criteria, and to focus on first-time COCP users. Several limitations should also be noted. First, although the high number of non-adherent participants was expected, it may have influenced our findings (Simmons et al. 2024). The observational analogue of the intention-to-treat effect was potentially diluted due to non-adherence, while the observational analogue of the adherence adjusted effect was potentially influenced by a healthy user bias due to censoring non-adherent participants. Second, we assumed conditional exchangeability after adjustment for baseline confounders. While we were able to adjust for many important factors, including baseline symptoms prior to COCP initiation, we lacked information on premenstrual symptoms. Since COCP is often prescribed to reduce premenstrual symptoms, participants with more severe premenstrual symptoms at baseline may have been more likely to initiate COCP. To reduce residual confounding from this source, we additionally adjusted for baseline mental health, BMI and parental country of birth, as these variables are associated with premenstrual symptoms. Third, we included eligible participants from the age when their baseline covariates were measured. Some participants (n=103) already used hormonal methods by then, hence they could not be included in any of the trials, therefore we missed some early COCP users. Fourth, although day-to-day data on COCP use were available, covariate data used to address confounding were drawn from a single research wave, assuming that baseline variables remained stable over time. Ideally, more granular, time-varying covariate data, particularly mental health and factors that may predict COCP initiation, would be used for adjustment in future work. Finally, the day-to-day data on COCP only reflects filled prescriptions, not actual intake, and we did not know if participants skipped the pill free week. Since we did not collect medication dairies, misclassification of COCP use and adherence could have influenced our findings.

In conclusion, this target trial emulation found no evidence that COCP increases internalizing or depressive symptoms in adolescents, nor did we find subgroups of women for whom the mental health side effects may be larger than others. Among adherent participants, COCP use may even reduce internalizing and depressive symptoms, suggesting a beneficial effect among those who tolerate COCP well. Notably, almost half of the first-time COCP users switched or discontinued use, and experiencing side effects could be one of the reasons. Therefore, these findings support a trial-and-error approach to contraception, underscoring the importance of monitoring with follow-up appointments, and providing information about alternatives, so that switching remains a straightforward option in contraceptive decision making.

## Data Availability

Data from the Generation R Study are available upon reasonable request to the director of the Generation R Study, subject to local, national and European rules and regulations.

## Acknowledgements

We gratefully acknowledge the contribution of the Generation R children and parents, staff, general practitioners, hospitals, midwives, and pharmacies in Rotterdam.

## Financial support

The general design of Generation R Study is made possible by financial support from the Erasmus Medical Center and the Erasmus University Rotterdam, the Netherlands Organization for Health Research and Development (ZonMW), the Netherlands Organisation for Scientific Research (NWO), the Ministry of Health, Welfare and Sport and the Ministry of Youth and Families. This work was supported by the Sophia Children’s Hospital Research Foundation (SSWO; WAR2025-16), Erasmus Medical Center (Erasmus MC^2^ Research Innovation), and Stichting Management Apothekers en de Gezondheidszorg (STIMAG).The funders had no role in the design and conduct of the study or the writing of the report.

## Conflicts of Interest

The authors have no conflicts of interest to declare.

## Ethical Standards

The Medical Ethics Committee of Erasmus MC in Rotterdam, the Netherlands, has approved the study in accordance with the Declaration of Helsinki of the World Medical Association (MEC-2015-749). Written informed consent was obtained from all participants.

## Supplementary Methods

### Deviations from the preregistered protocol

1. We conducted monthly trials instead of quarter trials to be able to include participants who initiated COCP and switched to other hormonal contraceptive methods within the same quarter year.
2. The age trials started at age 13 instead of age 12, because none of the eligible participants initiated COCP between age 12 and 13. The age trials ended at age 17 instead of age 16 because the age range of the research wave at baseline was 12.57 to 16.84 years, and the number of participants who initiated COCP increased substantially over time, resulting in a much larger sample size.
3. Weighting to the original cohort was not done because information on eligibility criteria was not available for all participants.

---

**Supplementary Table S1:** Overview of number participants per emulated trial.

| **Trial number** | **Age in months** | **Age in years** | **N initiating** | **N not initiating** | **N total** |
|---|---|---|---|---|---|
| 1 | 156 | 13.00 | 1 | 4 | 5 |
| 2 | 158 | 13.17 | 1 | 4 | 5 |
| 3 | 160 | 13.33 | 2 | 8 | 10 |
| 4 | 161 | 13.42 | 2 | 8 | 10 |
| 5 | 162 | 13.50 | 4 | 16 | 20 |
| 6 | 163 | 13.58 | 5 | 20 | 25 |
| 7 | 164 | 13.67 | 1 | 4 | 5 |
| 8 | 165 | 13.75 | 5 | 19 | 24 |
| 9 | 166 | 13.83 | 3 | 12 | 15 |
| 10 | 167 | 13.92 | 4 | 16 | 20 |
| 11 | 168 | 14.00 | 6 | 24 | 30 |
| 12 | 169 | 14.08 | 3 | 12 | 15 |
| 13 | 170 | 14.17 | 11 | 44 | 55 |
| 14 | 171 | 14.25 | 6 | 24 | 30 |
| 15 | 172 | 14.33 | 15 | 60 | 75 |
| 16 | 173 | 14.42 | 5 | 20 | 25 |
| 17 | 174 | 14.50 | 11 | 44 | 55 |
| 18 | 175 | 14.58 | 9 | 36 | 45 |
| 19 | 176 | 14.67 | 8 | 32 | 40 |
| 20 | 177 | 14.75 | 11 | 44 | 55 |
| 21 | 178 | 14.83 | 5 | 20 | 25 |
| 22 | 179 | 14.92 | 12 | 48 | 60 |
| 23 | 180 | 15.00 | 13 | 52 | 65 |
| 24 | 181 | 15.08 | 15 | 60 | 75 |
| 25 | 182 | 15.17 | 8 | 32 | 40 |
| 26 | 183 | 15.25 | 12 | 48 | 60 |
| 27 | 184 | 15.33 | 15 | 60 | 75 |
| 28 | 185 | 15.42 | 15 | 60 | 75 |
| 29 | 186 | 15.50 | 15 | 60 | 75 |
| 30 | 187 | 15.58 | 13 | 52 | 65 |
| 31 | 188 | 15.67 | 12 | 48 | 60 |
| 32 | 189 | 15.75 | 20 | 80 | 100 |
| 33 | 190 | 15.83 | 26 | 104 | 130 |
| 34 | 191 | 15.92 | 10 | 40 | 50 |
| 35 | 192 | 16.00 | 11 | 44 | 55 |
| 36 | 193 | 16.08 | 26 | 104 | 130 |
| 37 | 194 | 16.17 | 18 | 72 | 90 |
| 38 | 195 | 16.25 | 14 | 56 | 70 |
| 39 | 196 | 16.33 | 16 | 64 | 80 |
| 40 | 197 | 16.42 | 15 | 60 | 75 |
| 41 | 198 | 16.50 | 25 | 100 | 125 |
| 42 | 199 | 16.58 | 22 | 88 | 110 |
| 43 | 200 | 16.67 | 11 | 44 | 55 |
| 44 | 201 | 16.75 | 13 | 52 | 65 |
| 45 | 202 | 16.83 | 15 | 60 | 75 |
| 46 | 203 | 16.92 | 15 | 60 | 75 |

**Supplementary Table S2:** Details about the effect-modifiers and confounders.

|  |  |
|---|---|
| Internalizing or depressive symptoms | Measured and processed similarly as the outcomes (see Outcomes) using the Youth Self Report and the Child Behavior CheckList around the age of 14 years (Achenbach 2001). |
| ADHD symptoms | Measured and processed similarly as internalizing or depressive symptoms using the DSM-oriented scale consisting of 7 items from the Child Behavior CheckList, because parent reported ADHD symptoms have been shown to be more reliable as compared to self-report (Peterson et al. 2024). |
| Parental country of birth | Based on self-report by the mother during pregnancy, categorized into Dutch if both parents were in the Netherlands and non-Dutch if one or both parents were born abroad, in line with the classification of Statistics Netherlands (Kooijman et al. 2016). |
| Maternal education level | Based on self-report by the mother during pregnancy and categorized as Low (primary school; lower vocational training; intermediate general school; 3 years general secondary school), which typically corresponds to ≤12 years of education; Mid-low (>3 years general secondary school; intermediate vocational training; 1st year higher vocational training), in general corresponding with 13–15 years of education; Mid-high (higher vocational training; Bachelor's degree), typically matching with 16 or 17 years of education; and High (higher academic education; PhD), usually indicating 18 years of education or more. |
| Maternal religion | Based on self-report by the mother during pregnancy. |
| Body Mass Index | Calculated as weight in kilograms divided by height in meters squared. Height and weight were measured around 14 years without shoes and/or heavy clothing. |
| Age at menarche | Was assessed retrospectively around 14 years of age by questionnaire. Participants who had not yet reached menarche or who had missing data at that wave were reassessed at the subsequent wave around age 18. |
| Age at sexual debut | Was retrospectively assessed around 20 years of age by questionnaire, and sexual debut (y/n) was determined for each sequential age trial. |
| Acne at baseline | Was measured around 14 years, using a parent-report questionnaire assessing if the child had suffered from acne in the past 12 months. |
| Polygenic scores for major depressive disorder, anxiety and bipolar disorder | Were obtained via DNA samples collected from cord blood (Illumina 610K Quad Chip), or by venipuncture at 6 years of age (Illumina 660K Quad Chip). Genotyping was done separately for two independently genotyped subsamples. Genotyping procedures and subsequent processing have been described previously (Medina-Gomez et al., 2015). SNP weights were based on the summary statistics available from the most recently published GWAS and were computed using LDpred2-auto (Otowa et al. 2016, Mullins et al. 2021, Als et al. 2023). The PGSs were then calculated by Plink software (v1.9) and standardized to a mean of 0 and an SD of 1 (Tian et al. 2026). For these analyses, the first ten genetic principal components were included instead of parental country of birth. |
| Age | Age at start of the trial and outcome measurement were included as precision variables. |

**Supplementary Table S3:** ATC codes of hormonal contraceptive methods or medication the COCP users switched to after the start of the trials.

| **ATC code** | **Type** | **N** |
|---|---|---|
| G03AA07 | COCP with ethinyl estradiol 20 µg and levonorgestrel 100 µg | 33 |
| G02BA03 | Intra Uterine Device with levonorgestrel | 26 |
| G03AA12 | COCP with ethinyl estradiol and drospirenone | 23 |
| G03AC06 | Injection with medroxyprogesterone | 14 |
| G03AA09 | COCP with ethinyl estradiol and desogestrel | 10 |
| G03AC08 | Implant with etonogestrel | 9 |
| G03AA11 | COCP with ethinyl estradiol and norgestimate | 5 |
| G03AA14 | COCP with ethinyl estradiol and nomegestrol | 4 |
| G03AA10 | COCP with ethinyl estradiol and gestodene | 4 |
| G03DC02 | Norethisteron – not used for contraception | 3 |
| G03AA13 | COCP with ethinyl estradiol and norelgestromin | 2 |
| G03AC09 | Progesterone only pill with desogestrel | 2 |
| G02BB01 | Contraceptive ring with ethinyl estradiol and etonogestrel | 2 |
| G03HB01 | Ethinyl estradiol and cyproterone – not used for contraception | 2 |
| G03DA02 | Medroxyprogesterone – not used for contraception | 1 |
| G03CA03 | Estradiol – not used for contraception | 1 |

**Supplementary Table S4:**
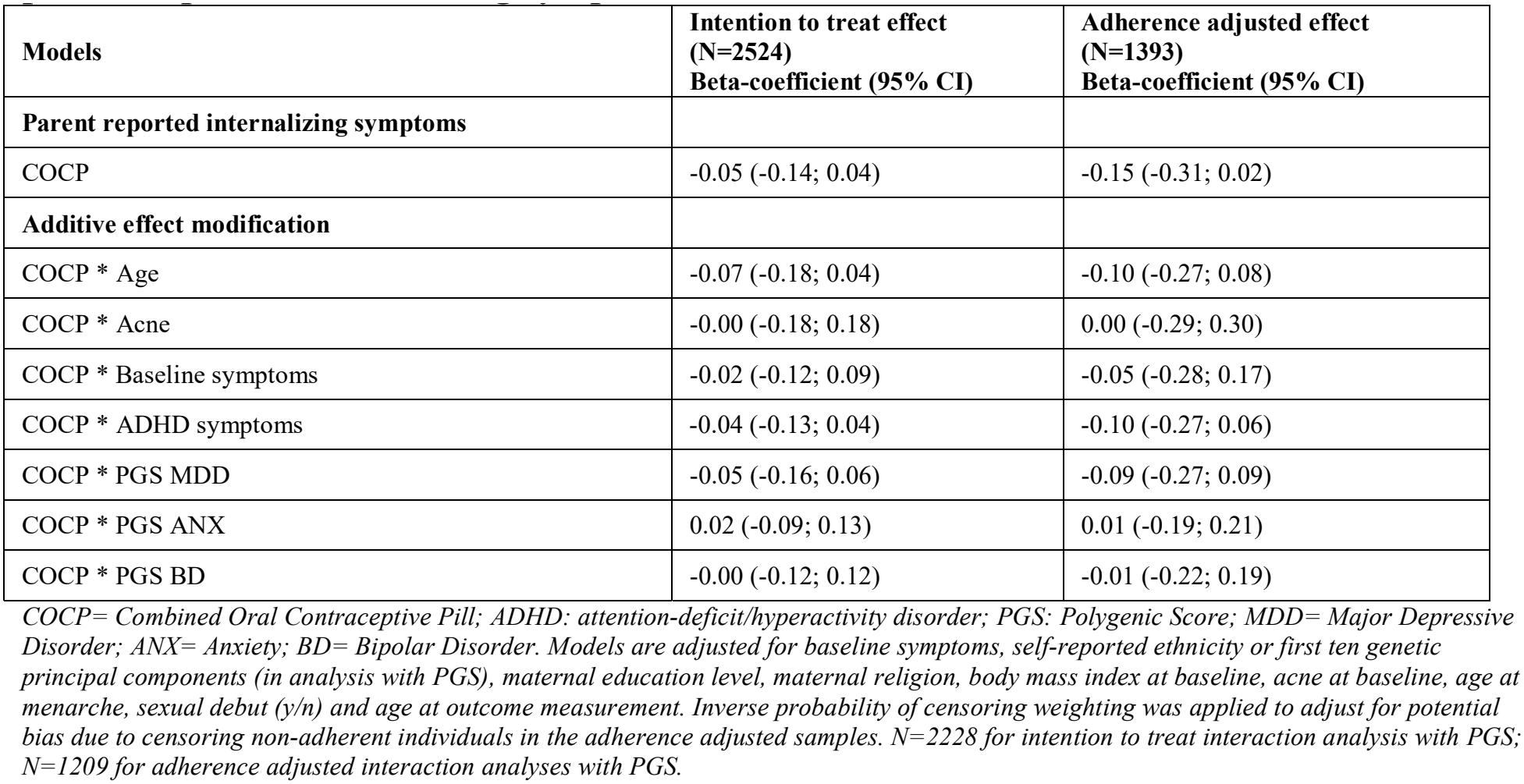
Estimated effects of COCP initiation between 13 and 17 years on parent-reported internalizing symptoms.

## Notes

### Competing Interest Statement

The authors have declared no competing interest.

### Author Declarations

The study has been approved by the Medical Ethics Committee of Erasmus Medical Center in Rotterdam, The Netherlands,

